# Survival and predictors of mortality among men with prostate cancer at a tertiary oncology centre in Lagos, Nigeria: a six-year retrospective cohort study

**DOI:** 10.64898/2026.12.25.26371472

**Authors:** Ovueferie Lilyfield Onanefe, Ayo S. Adebowale

**Author notes:** Corresponding author: Ovueferie Lilyfield Onanefe.

## Abstract

**Background:** Although prostate cancer is the most common malignancy in Nigeria, there are very few facility-level estimates of survival from Nigerian treatment centres. This study estimated overall survival and determined the factors associated with mortality in men treated for prostate cancer at a tertiary oncology centre in Lagos, Nigeria.

**Methods:** A retrospective cohort design was used. The records of 1458 men were reviewed who were diagnosed with prostate cancer based on a biopsy from January 2019 to December 2024. Time to event was calculated as the time from diagnosis to death or last documented contact. 1,372 records had computable follow-up, while 86 records had dates that were not usable. Of these, 711 had a documented outcome status, and were included in the main analysis cohort; 661 of whom were untraced were analysed in a prespecified sensitivity analysis. The Kaplan–Meier method was used to estimate overall survival and log-rank test was used to compare the survival between treatment groups. Two Cox proportional hazards models were fit, one without adjustment and the other with adjustment for the other factors. Significance level used for the analyses was 5%.

**Results:** The mean age of diagnosis was 65.1 (9.4) years. At presentation, 45.5% presented with Stage IV disease, 46.3% with bone metastasis, 66.9% with a PSA >20 ng/mL and 33.9% with ISUP grade group 5. In the main group, 167 deaths were recorded during a median follow-up period of 15.4 months. Overall survival was 90.4% at one year (95% CI 87.6–92.6), 83.4% at two years (79.6–86.5) and 73.4% at three years (68.3–77.8), with a median survival of 51.8 months (47.4–60.4). There was no significant difference in survival by surgery (p = 0.101), chemotherapy (p = 0.172), radiotherapy (p = 0.337) or hormonal therapy (p = 0.71). In the multivariable Cox model (n = 551, 104 deaths, concordance 0.766), four factors independently predicted mortality: bone metastasis, HR 3.99 (95% CI 2.42–6.57; p < 0.001); age per ten years, HR 1.45 (95% CI 1.17–1.79; p < 0.001); ISUP grade group per unit increase, HR 1.28 (95% CI 1.08–1.5; p = 0.003); and PSA per log unit, HR 1.19 (95% CI 1.06–1.34; p = 0.004). Two-year survival ranged from 49.8% to 89.9% in sensitivity analysis and hazard ratios remained unchanged with reasonable assumptions.

**Conclusions:** Prostate cancer patients at this centre are advanced, high grade. No treatment modality was found to have an independent survival benefit, with bone metastasis, older age and higher grade and PSA found to be independent predictors of death, reflecting the allocation by disease severity rather than by protocol. Absolute survival rates are affected by incomplete ascertainment of outcomes and improved follow-up in the registry is essential for accurate monitoring of cancer services.

## Introduction

Prostate Cancer is the second most diagnosed malignancy in men globally. (Sung et al., 2021). It is a disease characterized by the uncontrolled growth of cells within the prostate gland. The prostate is a walnut-sized organ located below the bladder in males, surrounding the urethra. It is a type of cancer that can spread to other parts of the body, particularly in those of advanced age. The disease is rare in men below the age of 45 and occurs more frequently in highly developed regions (Ferlay et al., 2010; Pernar et al., 2018). Key risk factors include advancing age, a family history of the disease, and African American heritage (. Among Black African men, prostate cancer stands as the most prevalent urological cancer.

In Africa, prostate cancer is the leading cancer in men, with GLOBOCAN 2020 estimates of about 93,000 new cases and 47,000 deaths across the continent, and particularly high mortality-to-incidence ratios compared with other regions. The high African mortality reflects late presentation, limited diagnostic and treatment capacity, and large gaps in screening and cancer services.. Regional reviews warn that cancer incidence and deaths in sub-Saharan Africa are set to rise rapidly with population growth and ageing, underlining urgent needs for investment in registries, early detection, pathology, and treatment infrastructure to narrow current disparities in outcomes. (Sharma et al., 2022; Culp et al., 2020)

In Nigeria, prostate cancer has emerged as the most diagnosed malignancy among adult men, with its incidence rising steadily each year. Data from the Ibadan Cancer Registry reveal that the proportional frequency of prostate cancer relative to other male cancers rose significantly from 4.45% to 10.5% over the past thirty years (Okolo et al., 2008). Prostate cancer predominantly affects older men, with incidence rising sharply after age 50 and nearly two-thirds of all new cases diagnosed in men aged 65 years and above (Tavukçu & Kaplan, 2021). Histological analyses of prostate tissue samples from various medical centres across Nigeria have reported incidence rates ranging between 22.4% and 37.4% (Oluwole et al., 2015). (Iheanacho & Enechukwu, 2025; Ntekim et al., 2023)

Survival outcomes are shaped by access to screening, the strength of treatment infrastructure, stage at diagnosis, socioeconomic circumstances and the availability of trained health professionals. Cancer registry data allow survival to be estimated as it is actually experienced within a population, and such estimates are essential for tracking incidence, survival and mortality and for shaping evidence-informed cancer policy.

Despite this, robust survival data from Nigeria remain scarce, particularly from the tertiary institutions where most patients receive specialised care. Most published Nigerian work describes incidence or clinicopathological patterns rather than time-to-event outcomes. Generating survival estimates from local data is necessary to understand how Nigerian patients fare relative to global trends, to counsel patients about prognosis, and to establish benchmarks against which cancer services can be measured. (Tolani et al., 2025; Akinremi et al., 2011)

This study therefore estimated overall survival among men with histologically confirmed prostate cancer managed at a tertiary oncology centre in Lagos, compared survival across the principal treatment modalities, and identified independent predictors of all-cause mortality.

## Methods

### Study design and setting

A retrospective cohort design was used. The study was conducted at the Medserve–Lagos University Teaching Hospital Cancer Centre (MLCC), Idi-Araba, Lagos, Nigeria. Established in 2019, the centre operates as a specialised oncology unit delivering radiotherapy, chemotherapy, hormonal therapy and surgical management, and is one of few centres in the country maintaining consistent cancer data including diagnostic information, treatment records and follow-up outcomes. As a referral centre it serves patients from Lagos and surrounding states, and its electronic cancer registry permits retrospective extraction of standardised patient-level data suitable for survival analysis.

### Study population and sampling

The target population comprised all male patients with histologically confirmed prostate cancer registered at the centre between January 2019 and December 2024. Total population sampling was used: all eligible patients registered in the study window were included rather than a probability sample, which is appropriate for a retrospective review of a defined clinical cohort. A total of 1,465 case folders were retrieved, of which 1,458 contained sufficient information for inclusion.

### Data collection and variables

Data were extracted retrospectively from case folders and the electronic registry using an Excel-based extraction template, reviewed and validated by an oncologist and trained registry staff before use. Four domains were captured: socio-demographic data (age at presentation and diagnosis, religion, ethnicity, employment, education, income); clinical and pathological data (PSA, Gleason score, ISUP grade group, NCCN risk category, stage, sites of metastasis, presenting symptoms, comorbidities, family history); treatment data (hormonal therapy, chemotherapy, radiotherapy, surgery); and outcome data (survival status, dates of registration, diagnosis, death or last follow-up).

The outcome was all-cause mortality. Continuous variables were grouped for interpretation: age (<60, 60–69, 70–79, ≥80 years), PSA at diagnosis (<10, 10–20, >20 ng/mL) and body mass index. Grade was recorded in the source data both as a Gleason score and as an ISUP grade group, and the two fields were not internally consistent. Both were therefore rederived from the recorded primary and secondary Gleason patterns: a score of 6 or below was assigned to grade group 1, 3+4 to group 2, 4+3 to group 3, any score of 8 to group 4, and scores of 9 and 10 to group 5. After this derivation the two classifications agree by construction.

### Outcome ascertainment and handling of incomplete follow-up

The outcome of interest was death from any cause. Survival time was calculated in months between the date of histological diagnosis and death (when documented) or until last documented contact with the centre (if not). If there was no date of diagnosis, the date of registration was used, and if there was no date of last visit, the date of last treatment was used. Records with no start or end date, and records with a non-positive follow-up interval, were not included in the time-to-event analysis.

The clinical status field in the registry was used to get the outcome status. The patients with a death record were considered as events. Patients who were recorded as alive, alive in remission, alive on treatment or in relapse were considered censored at last contact. There were a significant number of patients with no status recorded, or with status recorded as ‘not available’ — these patients were not classified and are referred to as ‘untraced’.

As a result of this, the primary analysis was limited to patients with an outcome status documented, since censoring patients who were not known to be alive would result in an overestimate of survival. Two pre-specified sensitivity analyses were then performed to ‘enclose’ the effect of this restriction. In the best case scenario, all patients with no trace were censored on their last contact date, and no patient died during the follow-up period. In the worst case, it was assumed that all patients who had not been traced were dead at the time of their last contact. Real survival has to be within these limits. To see if the Cox hazard ratios were similar across the three analyses as a measure of whether the prognostic conclusions were sensitive to the assumption made about the untraced patients. Comparisons were made between baseline characteristics of traced and untraced patients to determine if there was an association between loss to follow-up and disease severity.

### Statistical analysis

Analyses were performed in R version 4.3. Categorical variables were summarised as frequencies and percentages and continuous variables as means with standard deviations; denominators are reported for each variable because of item-level missing data. Overall survival was estimated using the Kaplan–Meier product-limit estimator and survival distributions were compared between treatment groups using the log-rank test. Unadjusted Cox proportional hazards models were fitted for each candidate predictor, and a multivariable model was then fitted including age, bone metastasis, ISUP grade group and PSA, these being the variables with a prior clinical rationale and sufficient completeness to support joint estimation. PSA was modelled on the logarithmic scale. Hazard ratios are reported with 95% confidence intervals, and the proportional hazards assumption was assessed using scaled Schoenfeld residuals. Statistical significance was set at p < 0.05.

Ethical approval was granted by the Health Research Ethics Committee of the College of Medicine, University of Lagos (CMUL/HREC/07/25/1974) before data collection commenced, and institutional permission was obtained from the management of the centre. The study analysed de-identified secondary clinical records and the requirement for individual informed consent was waived by the approving committee.

## Results

### Cohort and participant characteristics

The results of the analysis are presented in this chapter. From this 1,458 patient records were extracted from the registry, with 86 excluded due to the inability to determine a start or end date, or the computed follow-up interval being non-positive, leaving 1,372 records with computable follow-up time. Of these, 711 patients had a known outcome status and form the main cohort for all survival estimates and regression models. The 661 patients that were not traced are discussed separately in the sensitivity analysis in Section 4.5.

The median age at diagnosis was 65.1 (range 48 to 84) years and the median age at presentation was 67.1 (range 49 to 86) years, with a short time between first presentation and histological diagnosis. The largest age group was 60 to 69 years (40.5%), followed by 70 to 79 years (29.1%) and those below 60 years (25.6%); 4.8% were aged 80 years or above.

The majority of the participants were Christians (88.5%) and Yoruba ethnicity (50.1%) which is representative of the catchment population of a Lagos referral centre. Of those whose employment status was recorded, 53.8% were employed. 28.6% reported a history of smoking and 68.4% reported alcohol consumption. Comorbidity was prevalent: 72.0% had at least one comorbid condition, 61.2% had hypertension and 25.9% had diabetes. The information is provided in Table 4.1.

**Table 1.**
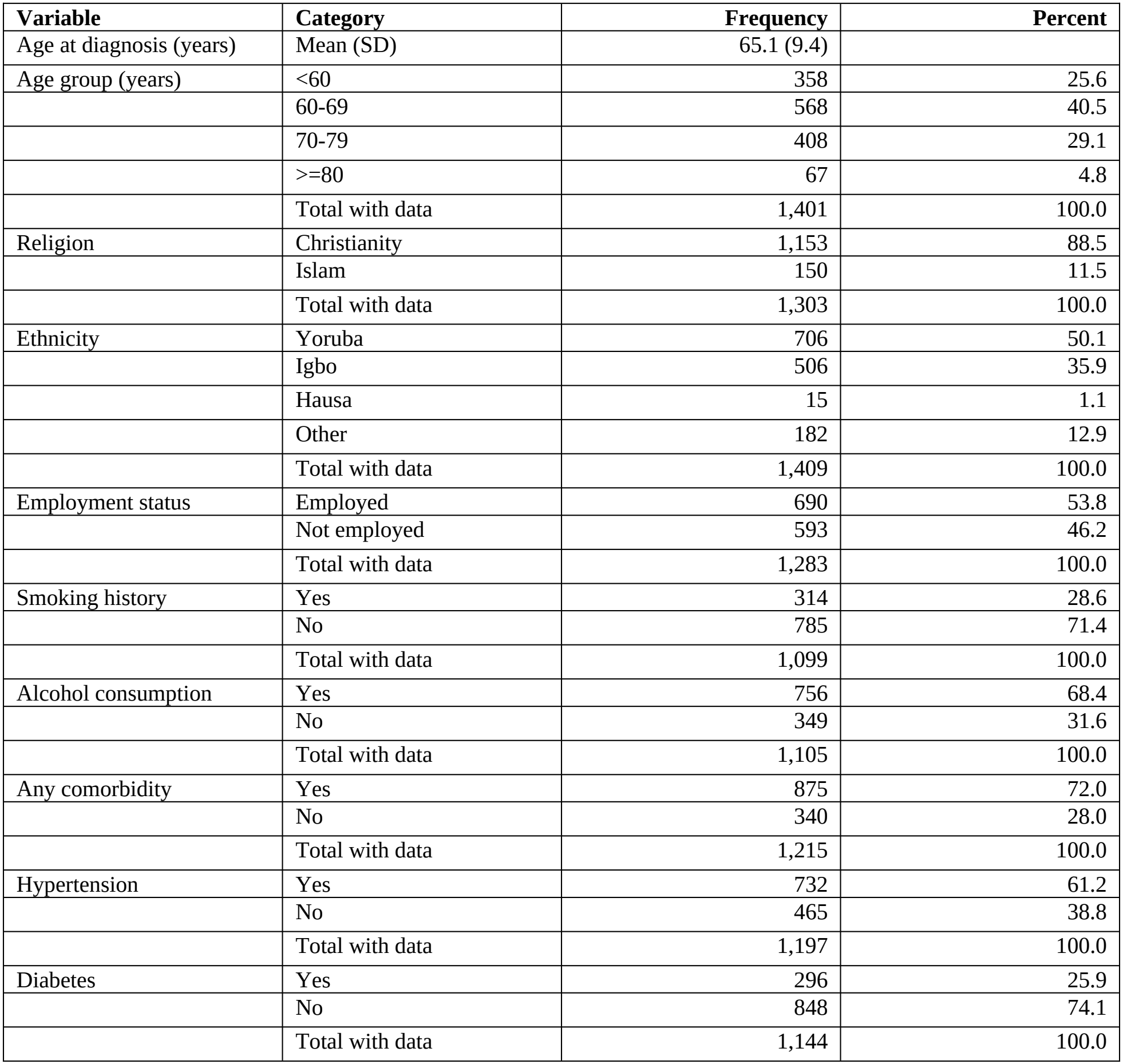
Socio-demographic characteristics of all participants (N = 1,458)

| **Variable** | **Category** | **Frequency** | **Percent** |
|---|---|---|---|
| Age at diagnosis (years) | Mean (SD) | 65.1 (9.4) |  |
| Age group (years) | <60 | 358 | 25.6 |
|  | 60-69 | 568 | 40.5 |
|  | 70-79 | 408 | 29.1 |
|  | >=80 | 67 | 4.8 |
|  | Total with data | 1,401 | 100.0 |
| Religion | Christianity | 1,153 | 88.5 |
|  | Islam | 150 | 11.5 |
|  | Total with data | 1,303 | 100.0 |
| Ethnicity | Yoruba | 706 | 50.1 |
|  | Igbo | 506 | 35.9 |
|  | Hausa | 15 | 1.1 |
|  | Other | 182 | 12.9 |
|  | Total with data | 1,409 | 100.0 |
| Employment status | Employed | 690 | 53.8 |
|  | Not employed | 593 | 46.2 |
|  | Total with data | 1,283 | 100.0 |
| Smoking history | Yes | 314 | 28.6 |
|  | No | 785 | 71.4 |
|  | Total with data | 1,099 | 100.0 |
| Alcohol consumption | Yes | 756 | 68.4 |
|  | No | 349 | 31.6 |
|  | Total with data | 1,105 | 100.0 |
| Any comorbidity | Yes | 875 | 72.0 |
|  | No | 340 | 28.0 |
|  | Total with data | 1,215 | 100.0 |
| Hypertension | Yes | 732 | 61.2 |
|  | No | 465 | 38.8 |
|  | Total with data | 1,197 | 100.0 |
| Diabetes | Yes | 296 | 25.9 |
|  | No | 848 | 74.1 |
|  | Total with data | 1,144 | 100.0 |

**Table 2.**
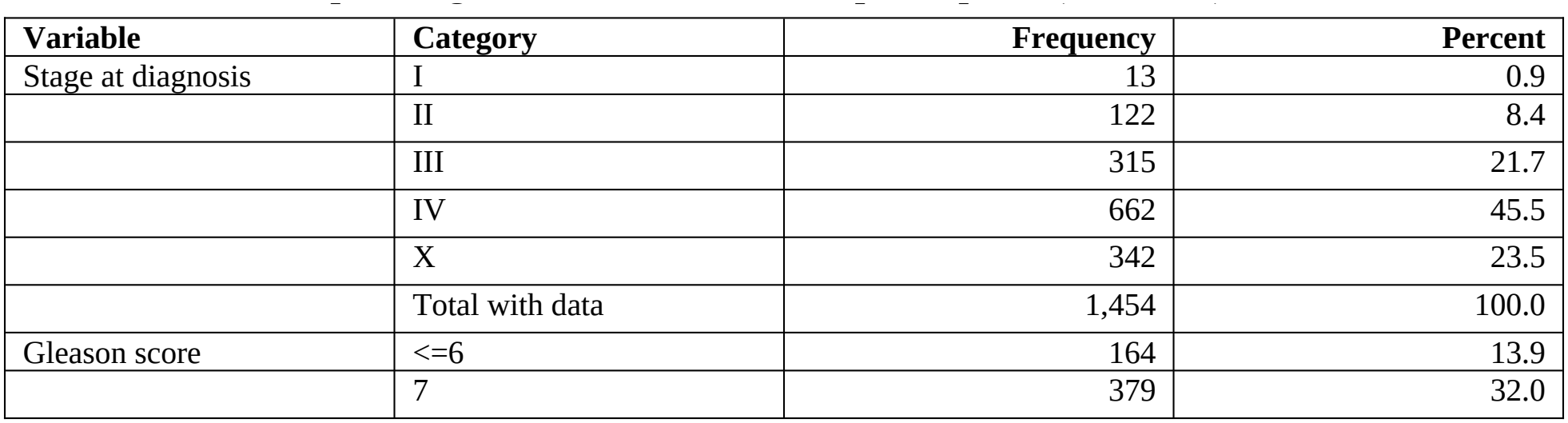
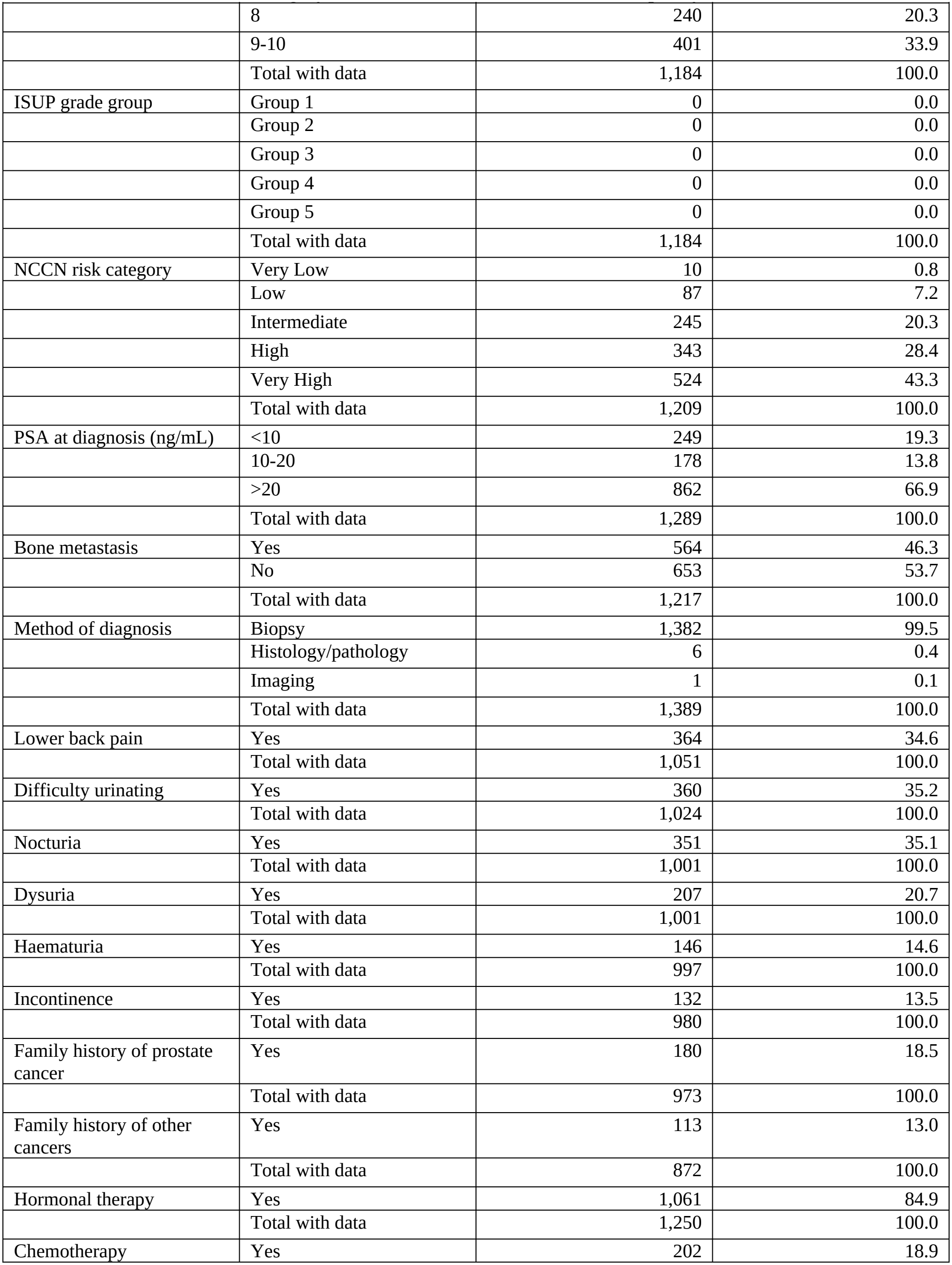
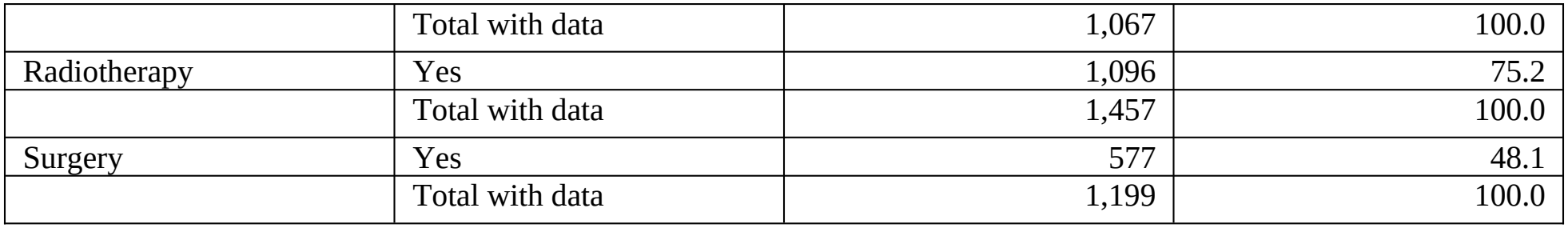
Clinical and pathological characteristics of all participants (N = 1,458)

| **Variable** | **Category** | **Frequency** | **Percent** |
|---|---|---|---|
| Stage at diagnosis | I | 13 | 0.9 |
|  | II | 122 | 8.4 |
|  | III | 315 | 21.7 |
|  | IV | 662 | 45.5 |
|  | X | 342 | 23.5 |
|  | Total with data | 1,454 | 100.0 |
| Gleason score | <=6 | 164 | 13.9 |
|  | 7 | 379 | 32.0 |
|  | 8 | 240 | 20.3 |
|  | 9-10 | 401 | 33.9 |
|  | Total with data | 1,184 | 100.0 |
| ISUP grade group | Group 1 | 0 | 0.0 |
|  | Group 2 | 0 | 0.0 |
|  | Group 3 | 0 | 0.0 |
|  | Group 4 | 0 | 0.0 |
|  | Group 5 | 0 | 0.0 |
|  | Total with data | 1,184 | 100.0 |
| NCCN risk category | Very Low | 10 | 0.8 |
|  | Low | 87 | 7.2 |
|  | Intermediate | 245 | 20.3 |
|  | High | 343 | 28.4 |
|  | Very High | 524 | 43.3 |
|  | Total with data | 1,209 | 100.0 |
| PSA at diagnosis (ng/mL) | <10 | 249 | 19.3 |
|  | 10-20 | 178 | 13.8 |
|  | >20 | 862 | 66.9 |
|  | Total with data | 1,289 | 100.0 |
| Bone metastasis | Yes | 564 | 46.3 |
|  | No | 653 | 53.7 |
|  | Total with data | 1,217 | 100.0 |
| Method of diagnosis | Biopsy | 1,382 | 99.5 |
|  | Histology/pathology | 6 | 0.4 |
|  | Imaging | 1 | 0.1 |
|  | Total with data | 1,389 | 100.0 |
| Lower back pain | Yes | 364 | 34.6 |
|  | Total with data | 1,051 | 100.0 |
| Difficulty urinating | Yes | 360 | 35.2 |
|  | Total with data | 1,024 | 100.0 |
| Nocturia | Yes | 351 | 35.1 |
|  | Total with data | 1,001 | 100.0 |
| Dysuria | Yes | 207 | 20.7 |
|  | Total with data | 1,001 | 100.0 |
| Haematuria | Yes | 146 | 14.6 |
|  | Total with data | 997 | 100.0 |
| Incontinence | Yes | 132 | 13.5 |
|  | Total with data | 980 | 100.0 |
| Family history of prostate cancer | Yes | 180 | 18.5 |
|  | Total with data | 973 | 100.0 |
| Family history of other cancers | Yes | 113 | 13.0 |
|  | Total with data | 872 | 100.0 |
| Hormonal therapy | Yes | 1,061 | 84.9 |
|  | Total with data | 1,250 | 100.0 |
| Chemotherapy | Yes | 202 | 18.9 |
|  | Total with data | 1,067 | 100.0 |
| Radiotherapy | Yes | 1,096 | 75.2 |
|  | Total with data | 1,457 | 100.0 |
| Surgery | Yes | 577 | 48.1 |
|  | Total with data | 1,199 | 100.0 |

**Table 3.**
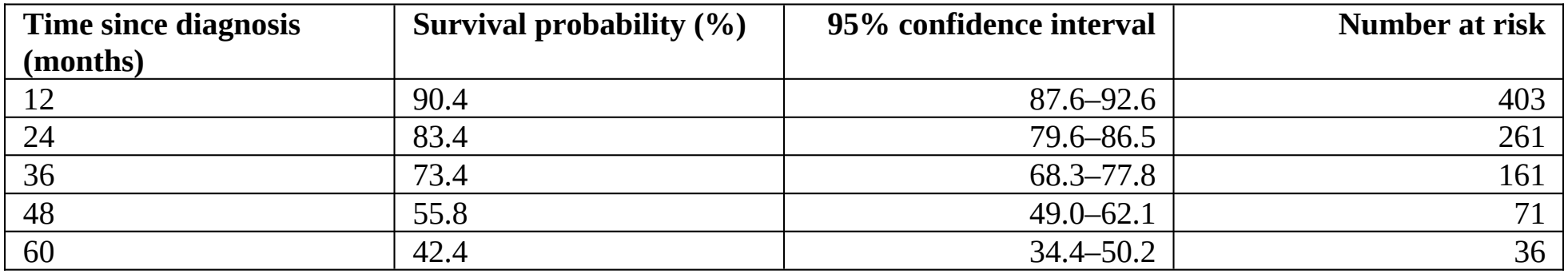
Overall survival estimates (n = 711, 167 deaths)

| **Time since diagnosis (months)** | **Survival probability (%)** | **95% confidence interval** | **Number at risk** |
|---|---|---|---|
| 12 | 90.4 | 87.6–92.6 | 403 |
| 24 | 83.4 | 79.6–86.5 | 261 |
| 36 | 73.4 | 68.3–77.8 | 161 |
| 48 | 55.8 | 49.0–62.1 | 71 |
| 60 | 42.4 | 34.4–50.2 | 36 |

**Table 4.** Survival by treatment modality.

| **Modality** | **Received: n (deaths)** | **Not received: n (deaths)** | **2-year OS (%) received** | **2-year OS (%) not received** | **Log-rank p** |
|---|---|---|---|---|---|
| Surgery | 282 (94) | 380 (67) | 79.7 | 86.6 | 0.101 |
| Chemotherapy | 87 (35) | 549 (126) | 82.2 | 82.3 | 0.172 |
| Radiotherapy | 619 (151) | 92 (16) | 82.5 | 90.9 | 0.337 |
| Hormonal therapy | 548 (127) | 120 (30) | 81.9 | 89.8 | 0.710 |

**Table 5.** Unadjusted Cox proportional hazards regression.

| **Variable** | **n** | **Deaths** | **Hazard ratio (95% CI)** | **p-value** |
|---|---|---|---|---|
| PSA (per log unit) | 655 | 143 | 1.37 (1.25–1.5) | < 0.001 |
| ISUP grade group (per group) | 617 | 117 | 1.41 (1.22–1.63) | < 0.001 |
| Bone metastasis (vs none) | 680 | 165 | 5.01 (3.35–7.48) | < 0.001 |
| Lower back pain (vs none) | 590 | 119 | 2.16 (1.5–3.11) | < 0.001 |
| Alcohol consumption (vs none) | 618 | 119 | 0.59 (0.41–0.84) | 0.004 |
| Age (per 10 years) | 697 | 159 | 1.29 (1.08–1.54) | 0.005 |
| Haematuria (vs none) | 577 | 114 | 1.63 (0.98–2.71) | 0.058 |
| Family history of prostate cancer | 632 | 129 | 0.63 (0.36–1.09) | 0.099 |
| Incontinence (vs none) | 570 | 111 | 1.53 (0.87–2.7) | 0.137 |
| Diabetes (vs none) | 644 | 136 | 0.77 (0.5–1.18) | 0.229 |
| Hypertension (vs none) | 652 | 136 | 0.83 (0.6–1.17) | 0.293 |
| Family history of other cancers | 592 | 122 | 0.79 (0.43–1.43) | 0.431 |
| Difficulty urinating (vs none) | 586 | 117 | 1.15 (0.79–1.69) | 0.470 |
| Smoking history (vs none) | 622 | 120 | 1.15 (0.76–1.72) | 0.513 |
| Any comorbidity (vs none) | 650 | 136 | 0.89 (0.63–1.27) | 0.531 |
| Dysuria (vs none) | 571 | 111 | 0.99 (0.58–1.68) | 0.960 |

**Table 6.** Multivariable Cox proportional hazards regression (n = 551, 104 deaths, concordance 0.766)

| **Variable** | **Hazard ratio** | **95% CI** | **p-value** |
|---|---|---|---|
| Bone metastasis (vs none) | 3.99 | 2.42–6.57 | < 0.001 |
| Age (per 10 years) | 1.45 | 1.17–1.79 | < 0.001 |
| ISUP grade group (per group) | 1.28 | 1.08–1.5 | 0.003 |
| PSA (per log unit) | 1.19 | 1.06–1.34 | 0.004 |

**Table 7.** Overall survival under three assumptions about untraced patients.

| **Analysis** | **n** | **Deaths** | **1-year OS (%)** | **2-year OS (%)** | **3-year OS (%)** | **Median OS (months)** |
|---|---|---|---|---|---|---|
| Primary: documented outcome | 711 | 167 | 90.4 | 83.4 | 73.4 | 51.8 |
| Optimistic: untraced assumed alive | 1,372 | 167 | 94.5 | 89.9 | 83.1 | 94.8 |
| Pessimistic: untraced assumed dead | 1,372 | 828 | 63.7 | 49.8 | 38.8 | 23.6 |

Disease was advanced at the time of diagnosis. The series consisted of 45.5% Stage IV disease and 21.7% Stage III disease with only 0.9% having Stage I disease. Another 23.5% were not recorded with a stage, which is of practical importance since unstaged disease cannot be optimally treated.

High-grade disease predominated. The Gleason score was rederived from the recorded Gleason pattern and 33.9% had a Gleason score of 9 or 10, 20.3% a score of 8, and only 13.9% a score of 6 or lower. The ISUP distribution corresponding to this has 33.9% in grade group 5. According to the NCCN criteria, 43.3% were very-high-risk and 28.4% high-risk.

Of those who had a PSA value at diagnosis, 66.9% had a PSA value greater than 20 ng/mL, with a median value of 43.0 ng/mL. Bone metastasis was recorded in 46.3%. In 99.5% of patients who had the diagnosis recorded, it was confirmed by biopsy; the remainder had the diagnosis confirmed by imaging alone or by histology/outside pathology report.

The commonest presenting complaints were lower back pain (34.6%), difficulty urinating (35.2%) and nocturia (35.1%); haematuria was recorded in 14.6%. 18.5% of the respondents reported a family history of prostate cancer. Hormonal therapy was the most common treatment received (84.9%), followed by radiotherapy (75.2%), surgery (48.1%) and cytotoxic chemotherapy (18.9%). All information is given in Table 4.1.2.

### Overall survival

Of the 711 patients with a known outcome, 167 patients died during a median follow-up of 15.4 months (maximum 143.0 months). The Kaplan–Meier survival function is displayed in Figure 4.2, and the number of patients at risk is listed below the time axis.

**Figure 1.**
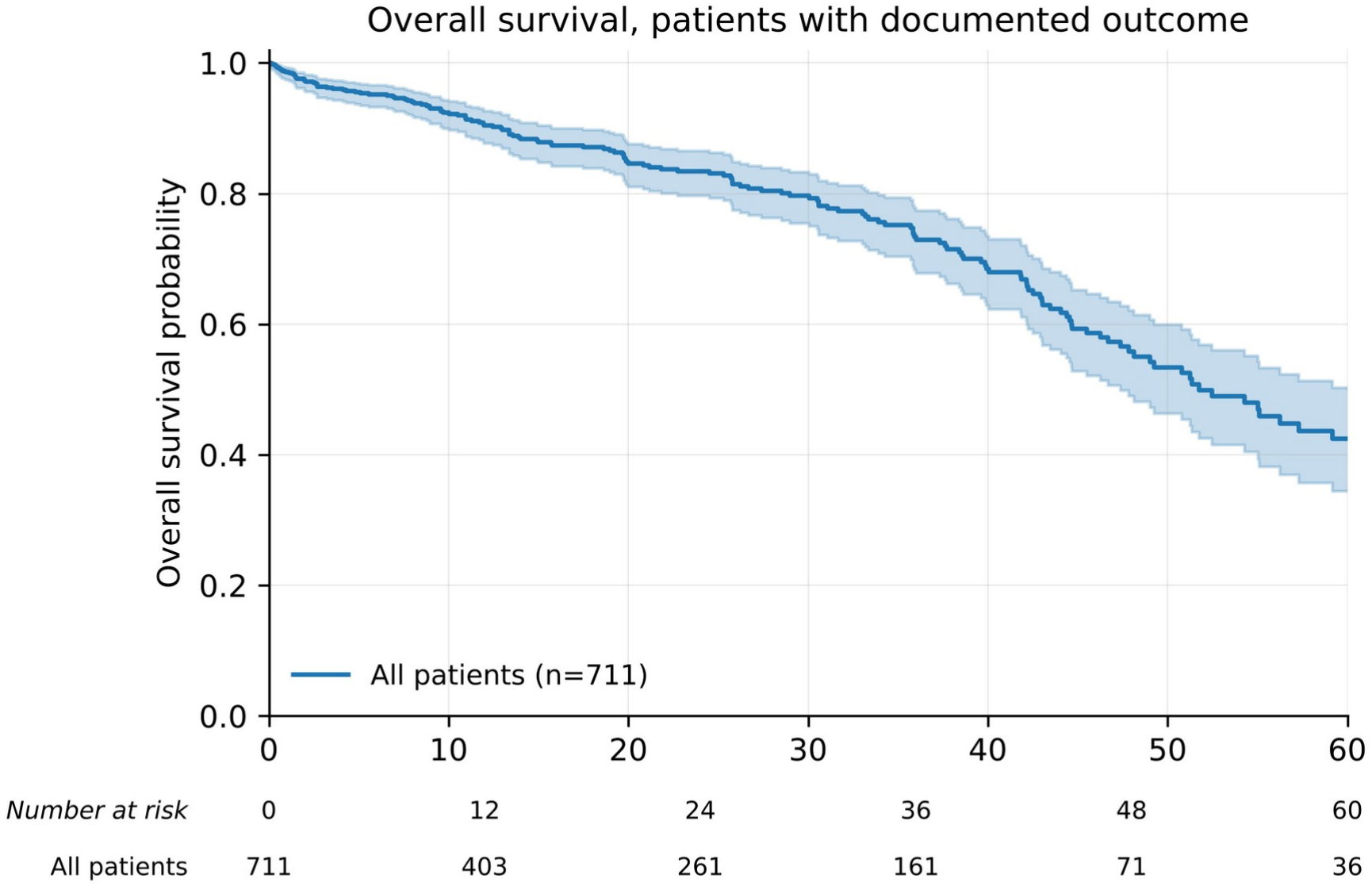
Kaplan–Meier survival function for the primary cohort, with number at risk.

**Figure 2.**
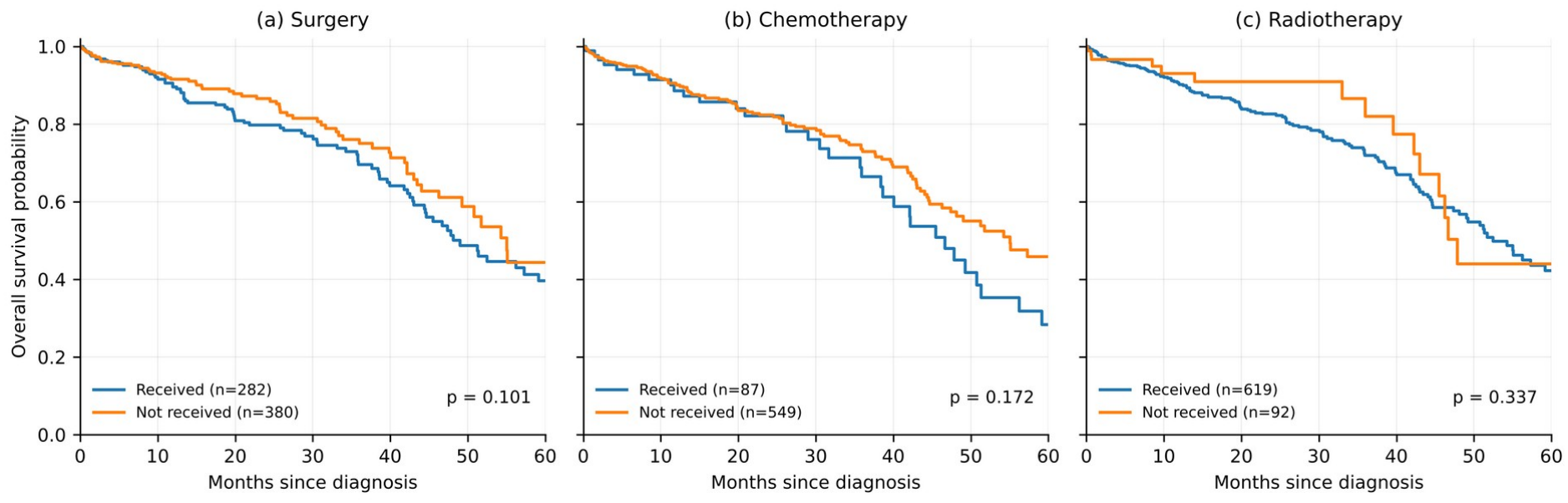
Overall survival by receipt of (a) surgery, (b) chemotherapy and (c) radiotherapy.

**Figure 3.**
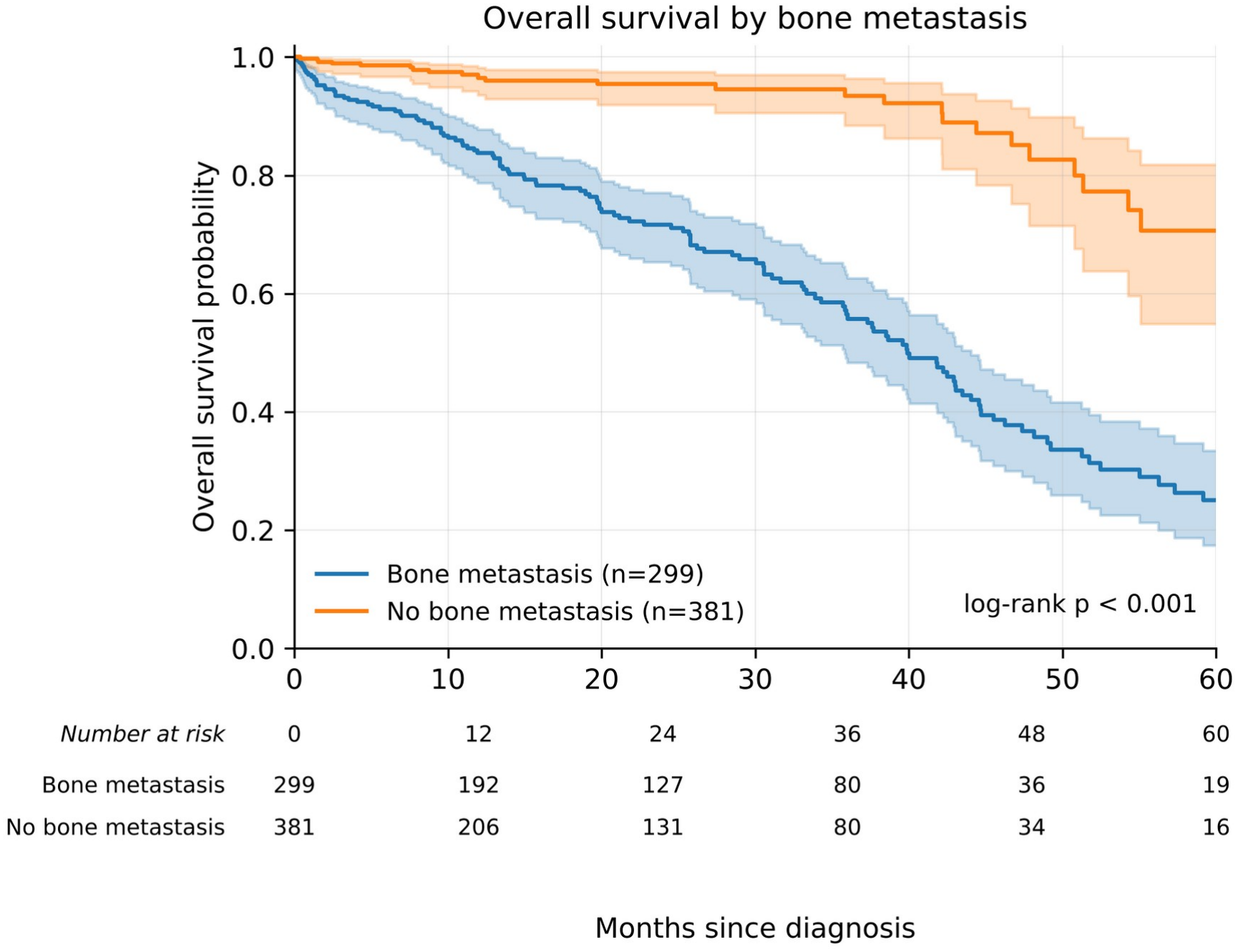
Overall survival by presence of bone metastasis.

**Figure 4.**
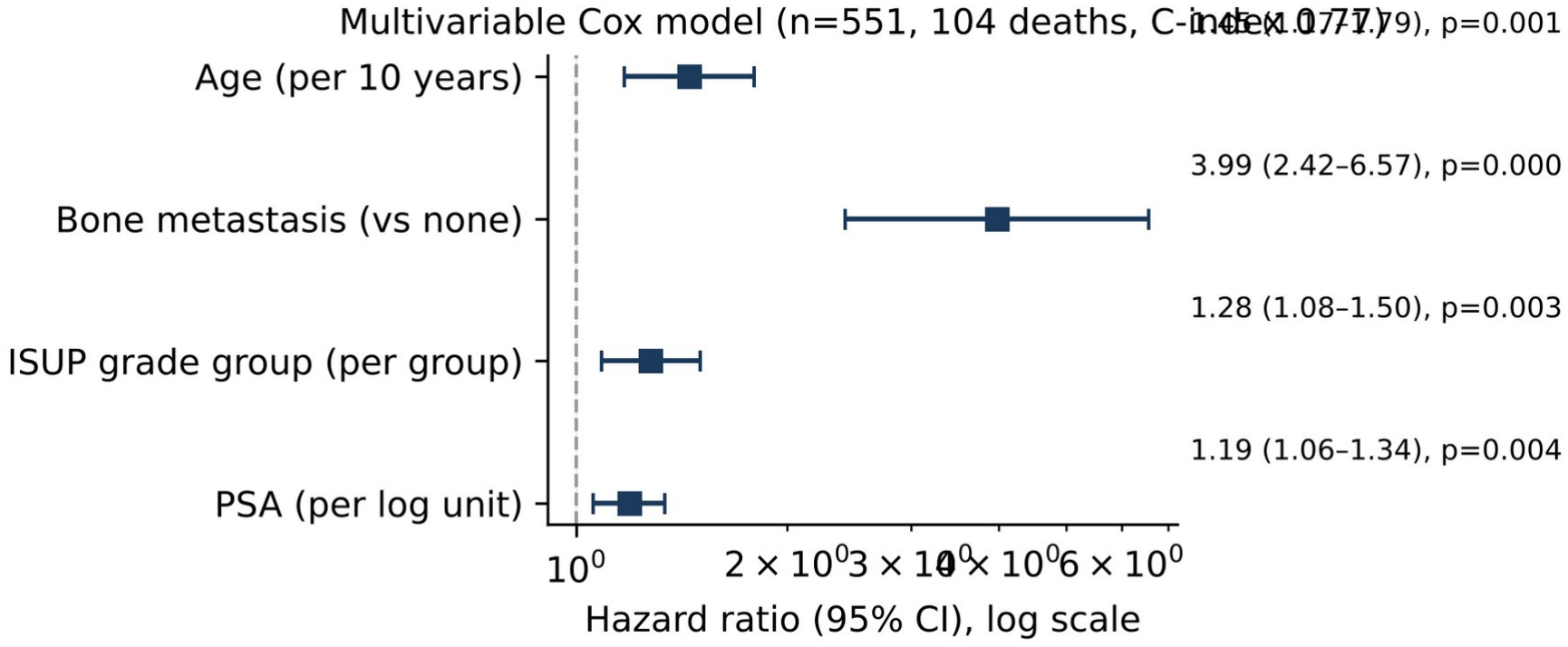
Forest plot of the multivariable Cox regression model.

**Figure 5.**
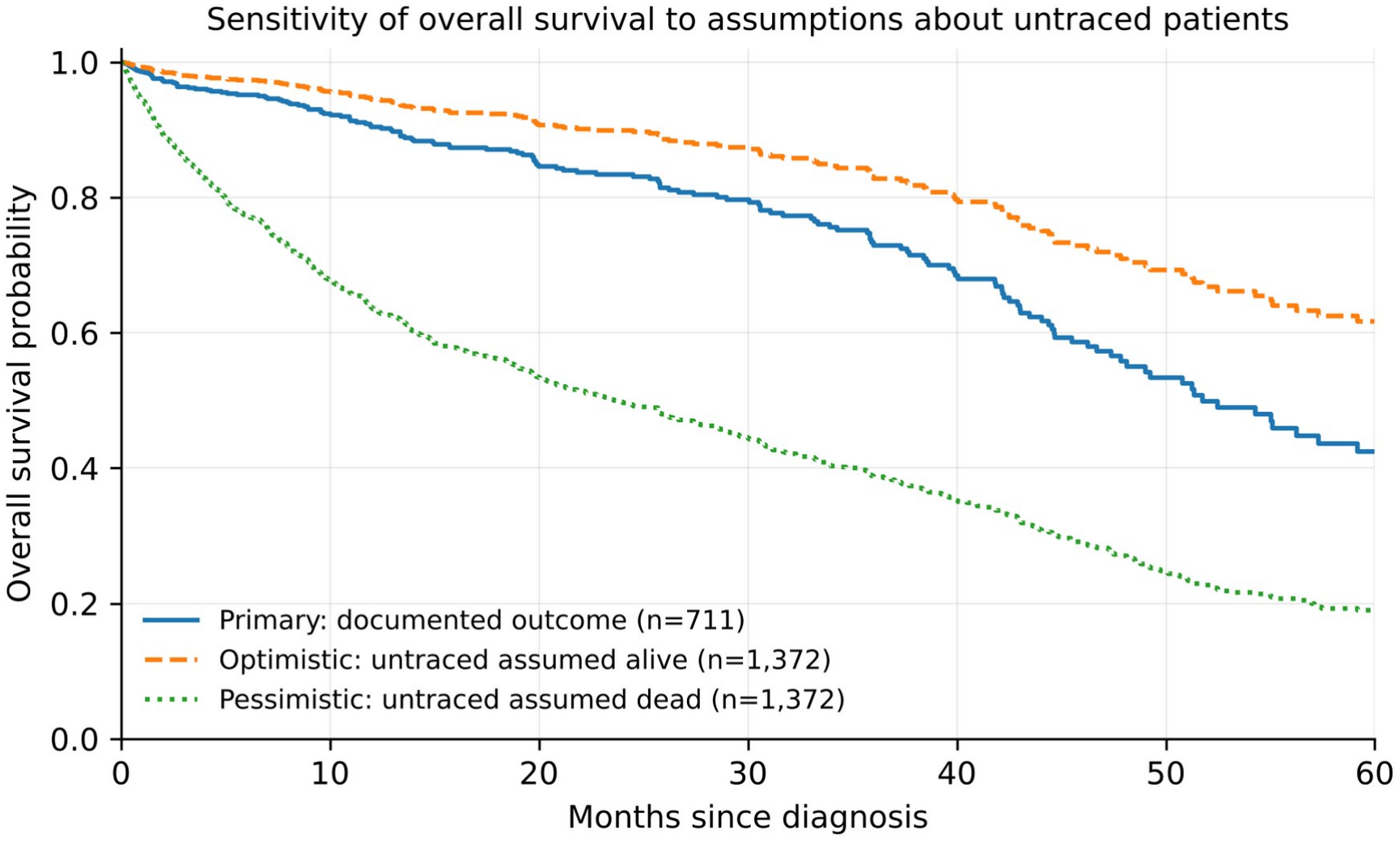
Sensitivity of the survival function to assumptions about untraced patients.

Overall survival was 90.4% at 12 months (95% CI 87.6–92.6), 83.4% at 24 months (79.6–86.5), 73.4% at 36 months (68.3–77.8), 55.8% at 48 months (49.0–62.1) and 42.4% at 60 months (34.4–50.2). The median survival time was 51.8 months (95% CI 47.4–60.4), which indicates that half of the patients had survived for only about 4.3 years after their diagnosis. Estimates beyond 4 years are based on a smaller subset, making estimates after 4 years less precise; the number at risk at baseline was 711, and at 12, 24, 36 and 60 months was 403, 261, 161 and 36, respectively. The rates are summarised in Table 4.2.

### Survival by treatment modality

The survival of patients receiving each of the four main treatment modalities was compared with the survival of patients not receiving these treatments. Surgery was performed in 282 patients, 94 of whom died, and in 380 patients who did not undergo surgery, 67 of whom died; the differences in survival rates at two years were not statistically significant (log-rank p = 0.101).

Of 87 patients who received cytotoxic chemotherapy, 82.2% survived 2 years compared with 82.3% of 549 patients who did not receive chemotherapy (p = 0.172). Sixty-one nine patients received radiotherapy and 82.5% survived for two years compared to 90.9% (p = 0.337). 548 patients had received hormonal therapy, and the 2-year survival rate was 81.9% compared to 89.8% (p = 0.71). There were no significant differences between the four comparisons. The comparisons are displayed in Figures 4.3.1 to 4.3.3, and summarised in Table 4.3.

These results should not be interpreted as indicating that the treatments do not work. Treatment was not random but rather was assigned based on clinical indications and the patients treated with chemotherapy and radiotherapy tended to have more advanced or metastatic disease and a higher baseline risk of death. This confounding by indication reduces, and potentially even counteracts, any real effect of the treatment and cannot be separated by the observational design.

### Predictors of mortality

Unadjusted Cox proportional hazards models were fitted for each candidate predictor; the results are presented in Table 4.4.1. Bone metastasis had the highest unadjusted association with death (HR 5.01, 95% CI 3.35–7.48; p < 0.001). Increasing ISUP grade group, HR 1.41 (95% CI 1.22–1.63; p < 0.001), higher PSA on the logarithmic scale, HR 1.37 (95% CI 1.25–1.5; p < 0.001), older age per ten-year increment, HR 1.29 (95% CI 1.08–1.54; p = 0.005), and lower back pain at presentation, HR 2.16 (95% CI 1.5–3.11; p < 0.001), were each associated with increased mortality. Haematuria showed a borderline association, HR 1.63 (95% CI 0.98–2.71; p = 0.058). Neither diabetes, HR 0.77 (95% CI 0.5–1.18; p = 0.229), nor hypertension, HR 0.83 (95% CI 0.6–1.17; p = 0.293), nor the composite comorbidity indicator, HR 0.89 (95% CI 0.63–1.27; p = 0.531), was significantly associated with survival.

A multivariable model was then fitted, which included age, bone metastasis, ISUP grade group and PSA, as these variables had a prior clinical rationale and were complete enough to allow for joint estimation. The model was constructed from 551 patients and 104 deaths, resulting in about 26 events per variable; this is sufficient for the model to be stable. Concordance index was 0.766, which is good discrimination, and the proportional hazards assumption was met as shown in the inspection of scaled Schoenfeld residuals.

All 4 variables remained independent. Bone metastasis was associated with a 3.99-fold increase in the hazard of death, HR 3.99 (95% CI 2.42–6.57; p < 0.001). Each additional decade of age increased the hazard by approximately 45%, HR 1.45 (95% CI 1.17–1.79; p < 0.001). Each one-group increase in ISUP grade increased the hazard by approximately 28%, HR 1.28 (95% CI 1.08–1.5; p = 0.003), and each log-unit increase in PSA by approximately 19%, HR 1.19 (95% CI 1.06–1.34; p = 0.004). The results are given in Table 4.4.2 and shown graphically in Figure 4.4.1.

The magnitude of the bone metastasis effect is demonstrated in Figure 4.4.2 (two-year survival: 76.5% for bone metastasis stage IV, 96.2% for bone metastasis stage III, 100.0% for bone metastasis stage II), and the stage-stratified curves are shown in Figure 4.4.3. There were 167 deaths observed and 147 of these deaths occurred in the 394 patients with Stage IV disease.

### Sensitivity analysis for incomplete outcome ascertainment

The robustness of the survival estimates to this incompleteness was examined as 661 patients with computable follow-up had no documented outcome status. Three analyses were performed: the primary analysis was performed only on patients with a known outcome, an optimistic analysis was performed assuming that all patients without a known outcome were censored as alive, and a pessimistic analysis was performed assuming that all patients without a known outcome were dead at the time of last contact.

In the primary analysis, the two-year survival rate was 83.4%, 89.9% with the optimistic assumption, and 49.8% with the pessimistic assumption; the three-year rates were 73.4%, 83.1% and 38.8%, respectively. The only real survival can take place within these limits. The three survival functions are displayed in Figure 4.5 and the estimates are given in Table 4.5.

Most importantly, the hazard ratios from the multivariable model remained constant in the primary and optimistic analyses: for bone metastasis, 3.99 and 3.55; for age per decade, 1.45 and 1.35; for ISUP grade, 1.28 and 1.27; and for log PSA, 1.19 and 1.15. The estimates are only dampened by the worst-case scenario, that is, if all patients who were not traced were to die immediately after their last contact, which is an unlikely scenario to describe the reality. The findings on who is more likely to die are therefore very solid, although the absolute survival rate is not exactly specified.

Patients who lost to follow-up were compared to traced patients to determine if loss to follow-up was associated with disease severity. The untraced were not more advanced: Stage IV disease occurred in 35.1% of untraced patients compared to 55.4% of traced patients; bone metastasis was seen in 48.4% of untraced compared to 44.0% of traced. The untraced group was less well assessed and had shorter contact, with 40.1% unstaged versus 5.6% of traced patients, 65.8% receiving radiotherapy versus 87.1% and median follow-up of 9.0 months versus 15.4 months. This is more typical of those who have attended for an opinion and are referred back to another hospital than those who died without record, but this latter group should not be ruled out. This comparison is given in Table 4.6.

## Discussion

Over a 6-year period, the survival of men treated for prostate cancer in a tertiary oncology centre in Lagos was studied. There are three points of interest. The disease was very advanced at presentation, with 45.5% of the series presenting at Stage IV and 46.3% with bone metastasis. Sixty-three percent (83.4% at two years, 73.4% at three years and a median of 51.8 months) of patients with documented outcome were alive at two years. No treatment modality had an independent survival advantage, but bone metastasis, older age and higher ISUP grade and PSA independently predicted mortality.

The stage distribution reflects the overall Nigerian and sub-Saharan African situation. It is well recognised that the majority of men present with locally advanced or metastatic disease, and this is reflected in the present findings from series from all over the country. A separate concern is the proportion of patients that could not be staged from the available records, as this limits treatment planning and indicates that not all patients receive a complete diagnostic workup prior to making treatment decisions. (Seraphin et al., 2021; Ugwumba & Nnabugwu, 2022; Jalloh et al., 2024).

The estimated survival is broadly consistent with hospital- and registry-based series elsewhere in sub-Saharan Africa, in which survival is substantially lower than in high-income settings and is driven principally by stage at diagnosis and constrained access to timely treatment rather than by tumour biology alone (Seraphin et al., 2021; Yahaya et al., 2020; Okoye, 2020).

The identification of bone metastasis as the dominant prognostic factor, with a 3.99-fold adjusted increase in hazard, is biologically plausible, and consistent with the international literature, where bone involvement is a marker of transition to incurable disease. The independent effects of grade and PSA also are consistent with known prognostic models; their appearance in this analysis, where no such association was seen in the earlier analysis of this dataset, is due to the increased number of ascertained deaths available, since the date of death was found in the clinical status field instead of in the sparsely completed date of death field. (Rusthoven et al., 2014; Bello, 2017; Loeb et al., 2015).

No significant difference in survival between the treatment modalities should be interpreted with care and not as proof of ineffectiveness. Most of the patients in the cohort are advanced and treatment allocation is based on disease severity, availability of services and cost of treatment, not protocol. Confounding by indication is particularly strong against the appearance of benefit because patients who are receiving chemotherapy are usually those with metastatic or castration resistant disease. (Degu et al., 2022; Cassell et al., 2019).

The results that there was no association between survival and comorbidity, hypertension and diabetes are inconsistent with some literature reports. In this cohort, the prognostic signal is mainly driven by the extent of disease at diagnosis, and 45.5% of patients present at Stage IV, leaving little residual variation to be explained by the effect of comorbidity. It should also be noted that diabetes was only recorded as a binary indicator and there was no information regarding glycaemic control, duration or treatment so the lack of association does not rule out an effect of poorly controlled diabetes. (Laurberg et al., 2024; Lehtonen et al., 2020; Giovannucci et al., 2010).

Haematuria and lower urinary tract symptoms at presentation are recognised markers of locally advanced disease, and their prognostic weight in this cohort is consistent with that interpretation (Just et al., 2018; Nnabugwu et al., 2016).

### Limitations

The main constraint is on outcome ascertainment. Of 1,372 patients with a computable follow-up, 661 did not have a known outcome status. The primary analysis was thus limited to the 711 patients with known outcome, and sensitivity analysis in Section 4.5 puts bounds on the effect of that restriction. The prognostic hazard ratios were not sensitive to reasonable assumptions, but the absolute survival estimates are not very precisely determined and should be interpreted as for patients who remained in care at this centre, not for all men who were diagnosed at this centre.

Random loss to follow-up is unlikely to occur in this context. Patients referred from other facilities often return to those facilities for further care and the centre does not follow them up; patients who die at home or in another facility are not identified. The comparison of traced and untraced patients in Section 4.5 suggests that the censoring of untraced patients was not systematic, which is reassuring, but it cannot prove it is non-informative.

Further limitations apply. The retrospective design relies on the completeness and accuracy of routine clinical documentation; performance status and treatment adherence were not well recorded and so all-cause mortality was analysed as opposed to cancer-specific mortality. There was a loss of some items resulting in a smaller sample for the multivariable model. Almost one-fourth of the series were not staged. The results are not representative of rural populations or other facilities that may have varying diagnostic and treatment capabilities. Socio-economic, genetic and dietary factors that have been shown to affect prostate cancer outcome were not available.

## Conclusions

The prostate cancer patients at this centre are men with advanced, high grade disease and survival at two years was 83.4% and at three years 73.4% with a median of 51.8 months. Bone metastasis, older age, higher ISUP grade group and higher PSA at diagnosis were independent predictors of mortality, and when combined, these factors had good discrimination between patients with high and low risk of death. None of the treatment modalities were associated with independent survival benefit, which is similar to the trend of disease severity-based allocation seen in the setting where most patients are present with incurable disease.

All of these findings suggest that treatment intensification is unlikely to be the main strategy to improve survival in this context and that earlier detection and more comprehensive assessment should be encouraged. They also recognize that incomplete outcome ascertainment is a limitation in the centre’s capacity to demonstrate the value of its services.

Three priorities follow. Earlier detection offers more prospect of survival gain than intensification of treatment at the stage most men currently reach care. Staging should be completed systematically, since nearly a quarter of this series could not be staged from available records. And outcome follow-up should be strengthened as a component of service development: a centre cannot demonstrate that its services improve survival if outcomes are not systematically ascertained.

## Declarations

### Ethics approval and consent to participate

Ethical approval was granted by the Health Research Ethics Committee of the College of Medicine, University of Lagos (CMUL/HREC/07/25/1974) prior to data collection. Institutional permission for use of the dataset was obtained from the management of the Medserve–Lagos University Teaching Hospital Cancer Centre. The study analysed de-identified secondary clinical records collected during routine care, and the requirement for individual informed consent was waived by the approving committee. All procedures were performed in accordance with the Declaration of Helsinki.

### Consent for publication

Not applicable. The manuscript contains no individual person’s identifying data.

### Availability of data and materials

The dataset analysed contains clinical records of identifiable patients and is not publicly available. De-identified data are available from the corresponding author on reasonable request, subject to approval by the Health Research Ethics Committee, College of Medicine, University of Lagos, and by the data access committee of the Medserve–Lagos University Teaching Hospital Cancer Centre.

### Competing interests

The authors declare that they have no competing interests, and have received no payments or services from any third party in the past 36 months for any aspect of this work.

### Funding

This research received no specific grant from any funding agency in the public, commercial or not-for-profit sectors.

### Authors’ contributions

OLO conceived and designed the study, obtained ethical approval, acquired and curated the data, performed the statistical analysis, prepared the figures and tables, and wrote the manuscript. ASA supervised the study, contributed to the design and analytical approach, and critically revised the manuscript. Both authors read and approved the final manuscript.

## Data Availability

The dataset analysed contains clinical records of identifiable patients and is not publicly available. De-identified data are available from the corresponding author on reasonable request, subject to approval by the Health Research Ethics Committee, College of Medicine, University of Lagos, and by the data access committee of the Medserve-Lagos University Teaching Hospital Cancer Centre.

## Acknowledgements

The authors thank the management and cancer registry staff of the Medserve–Lagos University Teaching Hospital Cancer Centre for facilitating access to the dataset, and the faculty of the Department of Epidemiology and Medical Statistics, University of Ibadan. This work derives from a dissertation submitted for the degree of Master of Public Health in Medical Demography at the University of Ibadan.

## Notes

### Competing Interest Statement

The authors have declared no competing interest.

